# An ex vivo human diseased-liver perfusion platform for multidimensional assessment

**DOI:** 10.64898/2026.12.22.26371311

**Authors:** Jisan Sun, Chiyi Chen, Kunning Zhang, Mengchen Xu, Qiming Zheng, Yan Xie, Wenjie Wu, Zhoubo Guo, Zhenglu Wang, Feihe Ma, Linqi Shi, Wentao Jiang

**Affiliations:** Department of Liver Transplantation, Tianjin First Central Hospital, Affiliated Hospital of Nankai University, Tianjin, China; Department of Liver Transplantation, First Central Hospital of Tianjin Medical University, Tianjin, China; School of Medicine, Nankai University, Tianjin, China; Key Laboratory of Functional Polymer Materials of Ministry of Education, Institute of Polymer Chemistry, State Key Laboratory of Medicinal Chemical Biology, Frontiers Science Center for New Organic Matter, Haihe Laboratory of Sustainable Chemical Transformations, College of Chemistry, Nankai University, Tianjin, China; Biological Sample Resource Sharing Center, Tianjin First Central Hospital, Affiliated Hospital of Nankai University, Tianjin, China

**Keywords:** Normothermic machine perfusion, Ex vivo human liver model, pH-responsive micelles, Drug delivery

## Abstract

Human whole-organ models could complement preclinical hepatic drug evaluation. Here, we assessed the feasibility of ex vivo normothermic machine perfusion (NMP) using 11 explanted end-stage diseased livers with viral, alcoholic, or metabolic etiologies, with or without hepatocellular carcinoma (HCC). All grafts met prespecified perfusion criteria within 90–170 min before a 4-h observation period. No significant pre–post-perfusion differences were detected in 11 non-tumor or 19 tumor microenvironment markers, although equivalence was not established. Single-cell and single-nucleus transcriptomics in one HCC-containing liver provided exploratory before-and-after comparisons. Indocyanine green clearance in three non-HCC cirrhotic livers demonstrated measurable hepatobiliary handling ex vivo (t₁/₂ = 65.6 ± 15.6 min; R15 = 41.8 ± 9.0%). As a proof of concept, pH-responsive and non-pH-responsive micelles were perfused through HCC-containing livers (n = 4 per group). The tumor-to-non-tumor fluorescence ratio was higher with pH-responsive micelles (6.19 ± 2.71 versus 1.57 ± 0.56; mean difference 4.61, 95% confidence interval 0.40–8.82; P = 0.039). These findings support the feasibility of short-term human liver NMP for exploratory nanocarrier distribution studies; larger controlled studies and orthogonal quantification are required to establish mechanistic and predictive validity.

## Introduction

Preclinical evaluation represents the interface between basic research and clinical translation, and its reliability directly influences the efficiency and success rate of drug development. However, systematic analyses indicate that only ∼14% of drug candidates entering phase I clinical trials ultimately achieve regulatory approval, with the rate even lower (∼3.4%) for oncology programs[1]. This high failure rate has multiple causes, including the limited ability of conventional preclinical models to recapitulate the complex physiological microenvironment of the human liver, which can contribute to deviations between the pharmacodynamic, pharmacokinetic, and toxicity profiles observed in animal experiments and those verified in humans.

In particular, cell lines, animal xenografts, and patient-derived organoids have been widely adopted as traditional models. Nevertheless, interspecies differences (e.g., plasma composition, osmotic pressure, blood flow perfusion, and immune responses)—together with the heterogeneity of pathological processes—lead to marked discrepancies between the enhanced permeability and retention (EPR) effect, pharmacokinetic profiles, and toxicity characteristics observed in animal models and those confirmed in humans[2]. Although humanized animal models, three-dimensional organoids, and organ-on-chip systems have improved predictive validity to some extent, these systems still lack the intact vascular architecture, hemodynamics, and multicellular interactions of whole organs, preventing the assessment of nanomedicine distribution, targeting, and release behavior in intact tissues.

Normothermic machine perfusion (NMP) maintains organs under ex vivo conditions by continuously supplying oxygenated blood and nutrients, preserving near-physiological metabolic activity. This approach provides a paradigm for drug evaluation that retains the human organ microenvironment[3]. In transplantation, a network meta-analysis of 12 randomized controlled trials involving 1,628 patients showed that NMP improves marginal graft preservation and reduces the risk of post-reperfusion syndrome compared with static cold storage (RR, 0.49; 95% CI, 0.24–0.96)[4]. Recently, NMP applications have expanded beyond organ preservation to disease modeling and drug evaluation. Using an NMP system, Tang et al. showed that diseased livers can be maintained during ex vivo perfusion for up to 60h[5]. Todd et al. reported functional preservation of end-stage liver disease livers under NMP[6], and Ding et al. examined nanoparticle enhanced permeability and retention (EPR) effects in a human kidney cancer ex vivo perfusion model[7]. More recently, Trebo et al. combined NMP of colorectal cancer liver metastasis-bearing human livers with single-cell and spatial transcriptomic profiling[8]. However, evidence for standardized drug evaluation across different human liver disease backgrounds remains limited, particularly for controlled comparisons of nanocarrier distribution.

Ding et al. demonstrated nanoparticle EPR effects and their correlation with animal models in a human kidney cancer NMP model[7], offering proof-of-concept evidence for organ perfusion in nanomedicine evaluation. However, the kidney and liver differ in vascular architecture (dual vs. single blood supply), pathological background (cirrhotic stroma vs. normal parenchyma), and nanomedicine exposure routes (first-pass effect vs. systemic circulation). Moreover, controlled human-tissue comparisons between pH-responsive and non-pH-responsive formulations remain limited. Such comparisons are needed to determine whether stimulus-responsive formulations alter tumor-associated distribution beyond nonspecific accumulation, without assuming clinical predictive validity in advance.

Hepatocellular carcinoma (HCC) is the fourth leading cause of cancer-related mortality worldwide[9]. pH-responsive nanocarriers have been developed to exploit the mildly acidic extracellular microenvironment of solid tumors, with preclinical studies demonstrating enhanced intratumoral delivery compared with non-pH-responsive counterparts[10]. However, their distribution behavior in human HCC tissue with an intact cirrhotic background has not been adequately characterized. Direct measurement of tumor pH, formulation-matched controls, and orthogonal quantification are particularly important for attributing observed enrichment to a pH-responsive mechanism.

Against this background, we used explanted livers encompassing viral, alcoholic, and metabolic etiologies, resected during liver transplantation from patients with end-stage liver disease. We evaluated short-term perfusion stability, histological and cellular features, and indocyanine green (ICG) handling. Using pH-responsive nanomicelles as a proof-of-concept model, with non-pH-responsive micelles as the control, we assessed tumor-associated fluorescence enrichment in human ex vivo HCC with an intact cirrhotic background. We aimed to establish the feasibility of a human whole-organ model for exploratory nanocarrier distribution studies and to identify the methodological requirements for future predictive validation.

## Methods

### 1. Study sample and ethics approval

The study protocol was approved by the Institutional Review Board of Tianjin First Central Hospital (approval no.: KYAP2025-167), and written informed consent for the use of discarded livers for research purposes was obtained from all patients. Discarded livers were procured from liver transplantations performed between December 2025 and June 2026. HCC was diagnosed according to the European Association for the Study of the Liver (EASL) clinical practice guidelines. Patients aged 18–65 years and having end-stage liver disease of any etiology, with or without HCC, were included. For patients with HCC, the following additional criteria were required: pre-transplant imaging evidence of tumor vascularity, a tumor diameter of ≥2 cm, and no prior locoregional or systemic antitumor therapy. The exclusion criteria were as follows: (1) complete portal vein thrombosis, transjugular intrahepatic portosystemic shunt, or arterioportal fistula that would preclude portal vein cannulation or tumor perfusion; (2) tumor rupture or uncontrolled parenchymal injury during liver procurement; and (3) any other condition that would compromise perfusion or prevent achievement of NMP quality-control criteria.

A total of 11 discarded livers procured from liver transplantations were included, comprising hepatitis B virus (HBV)-related cirrhosis (n = 5, of which 3 had concomitant HCC), hepatitis C virus (HCV)-related cirrhosis with HCC (n = 2), alcoholic liver disease (ALD)-related cirrhosis (n = 2, of which 1 had concomitant HCC), and metabolic dysfunction-associated steatohepatitis (MASH) with HCC (n = 2). The sample allocation was as follows: All 11 livers were subjected to platform stability validation and immunohistochemical analysis; 3 livers without HCC (Cases 1, 2, and 6; etiologies: ALD, HBV, and HBV, respectively) underwent indocyanine green (ICG) hepatobiliary handling assessment. Eight livers with HCC were consecutively enrolled based on availability and allocated alternately by an independent investigator according to the temporal sequence of procurement [1st, 3rd, 5th, and 7th procured livers to the pH-responsive nanomicelle group (Cases 3, 4, 5, and 7, respectively) and 2nd, 4th, 6th, and 8th to the non-pH-responsive micelle control group (Cases 8, 9, 10, and 11 respectively)]. Personnel performing pathological evaluation and fluorescence quantification were blinded to group allocation. The final micelle concentration in the perfusate was 0.1 mg/mL in both groups. One HBV-related cirrhotic liver with HCC (Case 7) was selected for exploratory multi-modal transcriptomic analysis [single-cell RNA sequencing (scRNA-seq) and single-nucleus RNA sequencing (snRNA-seq)]. Randomization was not performed; allocation was based on the availability of discarded livers and the clinical operative schedule (Fig. 1).

**Fig. 1.**
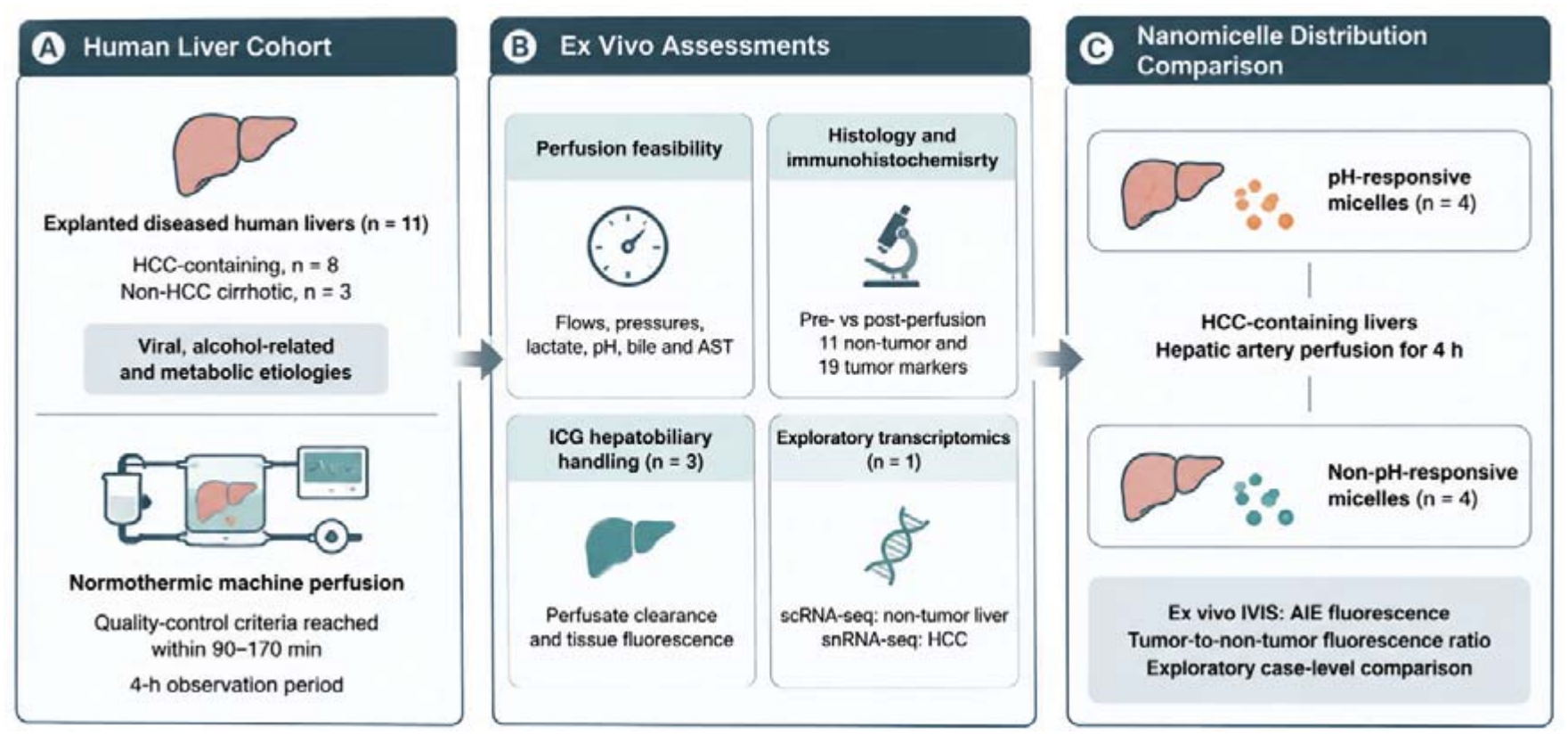
Experimental Design and Ex Vivo Human Liver Perfusion Workflow.

### 2. Vascular preparation and ischemia-free procurement of discarded livers

For liver transplantation, the proper hepatic artery and its branches (left, middle, and right hepatic arteries) were fully mobilized and preserved proximal to the liver, with aberrant hepatic arteries preserved if present; the vessels were not divided at this stage. Simultaneously, the main portal vein trunk was mobilized and preserved with sufficient length.

To minimize reperfusion injury, pre-cannulation was performed via the ligamentum teres–umbilical venous route. The procedure comprised the following steps: (1) Before hepatic vascular clamping, a perfusion catheter (22-F chest drainage tube) was inserted through the ligamentum teres into the umbilical vein; the catheter tip was advanced to the sagittal portion of the portal vein, and adequate backflow was confirmed before fixation. The catheter was filled with heparinized saline (10,000 U/L), clamped, and kept in reserve. (2) The sequence of vessel division was the hepatic artery, portal vein, and hepatic veins. During division of the hepatic artery, ∼0.5 cm of the proper hepatic artery was preserved on the liver side for subsequent cannulation. During division of the portal vein, approximately 1 cm of the portal vein was preserved on the liver side. Finally, the suprahepatic and infrahepatic inferior vena cava were rapidly divided to complete liver excision. All maneuvers were performed without compromising vascular anastomosis in the recipient. (3) Immediately after excision, the discarded liver was transferred to the pre-warmed and stabilized NMP system.

Without delay, the pre-positioned ligamentum teres catheter was connected to the portal vein perfusion circuit to restore portal perfusion, while the main portal vein trunk was occluded with a vascular clamp. The arterial cannula assembly was inserted into the hepatic artery stump and secured, and then it was connected to the hepatic artery perfusion circuit to restore arterial perfusion. The portal vein cannula assembly was inserted into the main portal vein trunk and secured, and after air was evacuated, portal venous perfusion was switched from the ligamentum teres catheter to the portal vein trunk cannula to complete all circuit connections. All time points were documented, including vascular clamping time, portal vein reperfusion time, and arterial reperfusion time.

### 3. Normothermic machine perfusion system and perfusion protocol

A dual-channel NMP system was used, allowing for independent regulation of portal venous and hepatic arterial circuits (Fig. 2).

**Fig. 2.**
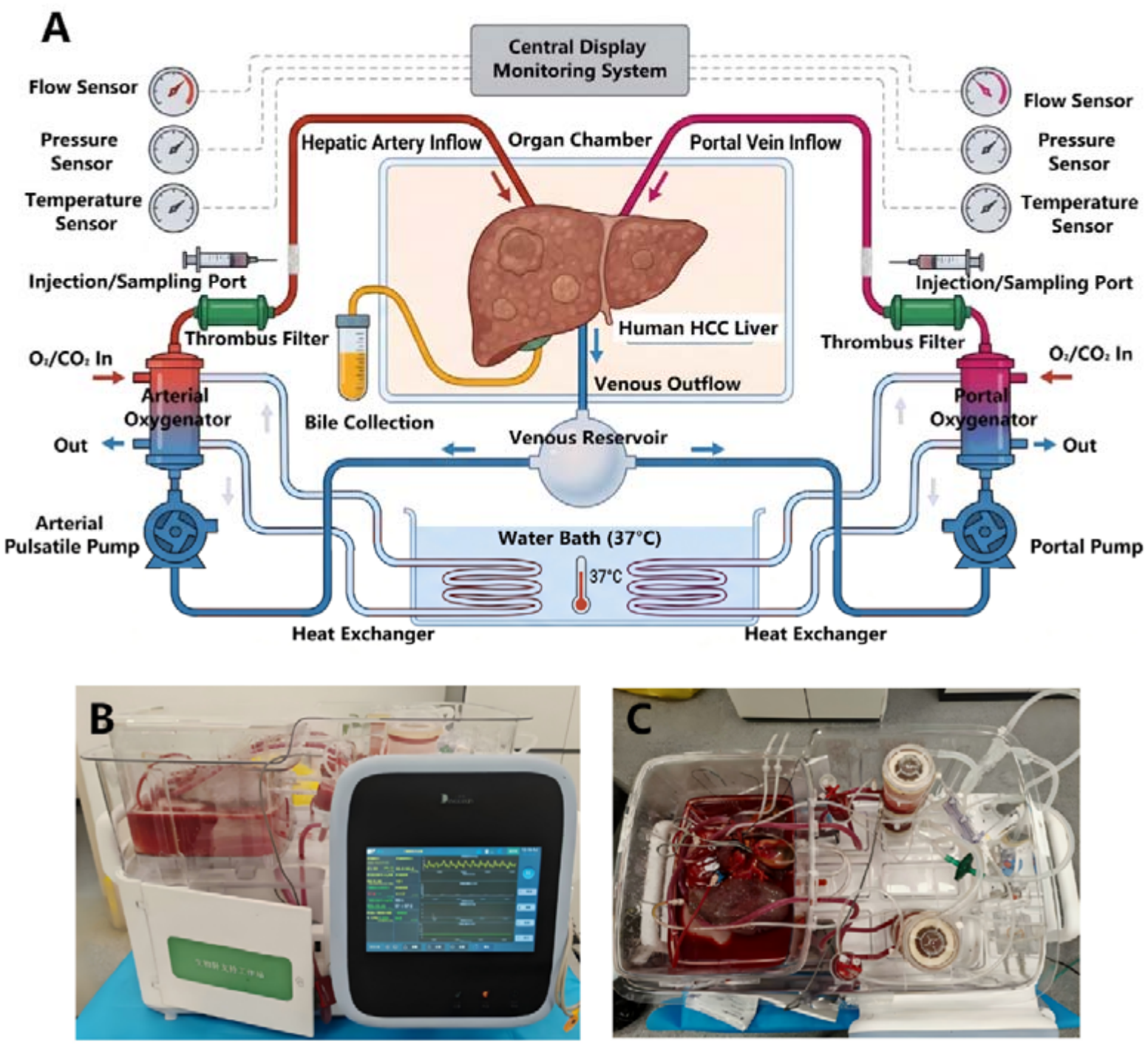
Dual-channel normothermic machine perfusion (NMP) system. (A) Schematic of the perfusion circuit: the hepatic arterial and portal venous circuits are independently regulated by separate pumps, each equipped with a membrane oxygenator (O_₂_ supply), a thrombus filter, and flow, pressure, and temperature sensors; injection/sampling ports on both circuits allow drug administration and perfusate sampling. Perfusate temperature is maintained at 37 °C by a circulating water bath; venous outflow recirculates through the venous reservoir, bile is collected separately, and all parameters are integrated into the central display monitoring system. (B, C) Photographs of the perfusion console with the touchscreen monitoring interface (B) and a human HCC liver undergoing perfusion in the organ chamber (C).

#### 3.1 Perfusion console and components

The perfusion console comprised a magnetically coupled pump drive unit, heat exchanger, multi-parameter monitoring module, and control and alarm system. The magnetically coupled pump drive unit transmitted power via magnetic coupling, with no direct physical contact between the drive unit and pump head. The rotor was suspended and operated within a magnetic field. This design achieved low shear force and minimal blood trauma. The drive unit supported pulsatile arterial modes (30–120 beats/min, adjustable frequency) to simulate physiological arterial flow and improve microcirculatory perfusion. The pump head priming volume was approximately 35 mL, with a flow range of 0–6 L/min. The heat exchanger controlled circulating water temperature via an independent thermostatic water bath module, achieving contactless heat exchange within the oxygenator to maintain perfusate temperature at 37°C ± 0.5°C. The multi-parameter monitoring module integrated pressure sensors (accuracy: ±2 mmHg), ultrasonic flow probes (accuracy: ±2%), temperature sensors (accuracy: ±0.2°C), and bubble sensors for air embolism detection and safety monitoring.

The control system allowed for centralized management and real-time regulation of perfusion parameters through a human–machine interface, comprising parameter setting, status monitoring, data management, and execution control modules. The execution control module—through closed-loop feedback algorithms—automatically adjusted magnetically coupled pump rotational speed and proportional flow-control valve aperture, supporting both pressure- and flow-constant modes, with a regulation response time of <10 s and steady-state error within ±5% of the preset value. The alarm system integrated multi-level acoustic and optical alarm modules; the primary alarm events included pressure anomalies, flow interruption, temperature anomalies, insufficient fluid level, and bubble detection. All monitoring, control, and alarm events were automatically logged in the system records.

All core components in direct contact with the perfusate were rigorously sterilized. Tubing sets, magnetically coupled pump heads, membrane oxygenators, and filters were single-use and sterile-packaged. The organ chamber and tubing connectors were sterilized by ethylene oxide and reused.

#### 3.2 Perfusate composition

The total perfusate volume was adjusted according to liver size (1,000–1,300 mL). The base components comprised the following: ABO-matched whole human blood (800–1,150 mL), and 20% human serum albumin (150–200 mL). Electrolytes and nutrients were as follows: multiple trace elements (10 mL), 10% calcium gluconate (30 mL), and 25% magnesium sulfate (3 mL). The following were the additives used: heparin 17,500 U/day (anticoagulation), imipenem/cilastatin 1 g/day (anti-infection), compound amino acids (18AA-II) 10 mL/h (nutritional support), and methylprednisolone 500 mg/day (anti-inflammatory). Glycemic control was ensured by continuous infusion of 10% glucose solution with insulin, maintaining blood glucose at 5–15 mmol/L. pH control was ensured by titration of 5% sodium bicarbonate, maintaining perfusate pH at 7.35–7.45.

#### 3.3 Perfusion initiation and maintenance

System priming: The system was primed after assembly of the NMP console and tubing components. The oxygenator was activated [inspired oxygen fraction (FiO_2_), 40%; gas flow, 200 mL/min]. The initial portal vein (PV) perfusion flow was set at 500 mL/min, and according to hepatic resistance, it was progressively adjusted to 500–1,200 mL/min. The initial hepatic artery (HA) flow was set at 100 mL/min and progressively adjusted to 100–250 mL/min using pulsatile perfusion mode. The following parameters were monitored throughout perfusion: PV pressure, 10–50 mmHg (<70 mmHg permitted in high-resistance cirrhotic cases); PV flow, 500–1,200 mL/min; HA systolic pressure, 40–90 mmHg; HA pulsatile frequency, 60–120 beats/min; and HA flow rate, 100–250 mL/min. Oxygenator gas was a mixture of 95% O_2_ + 5% CO_2_, maintaining perfusate pO_2_ at 100–200 mmHg and pCO_2_ at 30–50 mmHg. Blood gas and biochemical indices were monitored every 30 min, and bile production was recorded hourly.

#### 3.4 Quality-control criteria and termination criteria

Quality-control criteria were as follows—(1) Hemodynamics: PV and HA flows within target ranges; (2) Metabolic function: lactate level showing a downward trend and remaining <5 mmol/L, with pH maintained at 7.35–7.45; (3) Hepatic function: sustained bile secretion (≥1 mL/h, or visible bile outflow) and stable aspartate aminotransferase (AST) and alanine aminotransferase (ALT) levels (increase < 100 U/L per 30-min interval). Drug experiments were initiated only after quality-control criteria were met. These criteria were used to standardize experimental initiation and were not intended or validated as criteria for transplant viability.

Termination criteria were as follows—(1) Lactate level persistently elevated to >10 mmol/L with no downward trend despite active adjustment for >2 h; (2) PV flow persistently at <500 mL/min or HA flow persistently at <100 mL/min with no improvement for 30 min; and (3) Uncontrolled hemorrhage or mechanical failure. Perfusion was terminated when termination criteria were met, and data from such cases were excluded from subsequent analyses.

### 4. Indocyanine green perfusion and hepatobiliary handling assessment

To assess hepatocellular uptake and excretory handling in the NMP system, ICG perfusion experiments were performed using three explanted cirrhotic livers without HCC. After the NMP system reached quality-control criteria, ICG (25 mg; Dandong Medical Innovation Pharmaceutical, China) was administered via the venous return circuit. Perfusate samples were collected at 0, 5, 15, 30, 60, 90, 120, 180, and 240 min after injection. ICG concentration was determined by fluorescence spectrophotometry (F-7000, Hitachi, Japan; excitation 785 nm/emission 830 nm), and the elimination half-life (t1/2), clearance (CL), and 15-min retention rate (R15) were calculated.

Wedge biopsies of non-tumor liver tissue were obtained at 30, 60, 120, 180, and 240 min after injection. Fluorescence images were acquired immediately using an in vivo imaging system (IVIS Spectrum, PerkinElmer, USA; excitation 745 nm/emission 800 nm), and the mean fluorescence intensity of non-tumor liver tissue was calculated. The derived ICG kinetic parameters and tissue fluorescence intensity changes were descriptively compared with published ICG profiles; these comparisons were not treated as paired in vivo validation.

### 5. Multi-modal validation of platform fidelity

#### 5.1 Histopathology

Non-tumor liver tissue was collected from all eleven discarded livers, and tumor tissue from the eight HCC-containing livers, at the perfusion endpoint. Samples were fixed in 4% paraformaldehyde, paraffin-embedded, and sectioned at 5 μm for hematoxylin and eosin (H&E) staining. Histological features were evaluated by two independent pathologists under blinded conditions; the assessment parameters included cellular morphological integrity, necrotic area (<10% defined as good viability), and apoptotic cell count. Paired comparisons were made between pre-perfusion in vivo biopsy tissue and post-perfusion ex vivo tissue.

#### 5.2 Immunohistochemistry

Non-tumor liver tissue (n = 11, paired design): For all eleven discarded livers, pre- and post-perfusion biopsy samples were subjected to immunohistochemical analysis. After dewaxing, rehydration, antigen retrieval, and endogenous peroxidase blocking, tissue sections were incubated with the following primary antibodies: anti-CK19 (biliary epithelial cell marker), anti-CD31 (endothelial cell marker), anti-α-SMA (activated hepatic stellate cell marker), anti-Ki-67 (proliferating cell marker), anti-HepPar-1 (hepatocyte marker), anti-CD68 (macrophage marker), anti-CD3 (T cell marker), anti-CD4 (helper T cell marker), anti-CD8 (cytotoxic T cell marker), anti-CD20 (B cell marker), and anti-CD56 [natural killer (NK) cell marker]. Secondary antibody incubation and 3,3′-diaminobenzidine (DAB) chromogenic development were performed using the EnVision or streptavidin–peroxidase (SP) method, followed by hematoxylin counterstaining and mounting.

Tumor tissue (n = 8, paired design): For the eight livers with HCC, tumor core biopsies were obtained under ultrasound guidance at pre- and post-perfusion time points. Besides the 11 markers used for normal tissue, 8 tumor-microenvironment-specific markers were added—tumor vasculature and permeability markers: anti-CD34 [microvessel density (MVD)] and anti-vascular endothelial growth factor (VEGF); tumor stroma and barrier markers: anti-collagen I and anti-fibroblast activation protein-α (FAP); tumor metabolic microenvironment markers: anti-carbonic anhydrase IX (CA IX) and anti-hypoxia-inducible factor-1α (HIF-1α); and tumor immune microenvironment markers: anti-forkhead box P3 (FoxP3) and anti-programmed death-ligand 1 (PD-L1). Detection was performed using the same secondary antibody and chromogenic system.

Quantitative analysis: Whole-slide digital images of all immunohistochemical sections were acquired using a digital pathology scanning system (whole-slide scan, 20× objective). Semi-automated quantitative analysis was performed using ImageJ (v1.53; National Institutes of Health, USA). CK19, CD31, α-SMA, Ki-67, HepPar-1, CD68, CD3, CD4, CD8, CD20, CD56, FoxP3, PD-L1, collagen I, and FAP were expressed as a percentage of positive area. CD34 was expressed as MVD, defined as the number of CD34-positive vessels per high-power field (200× magnification) averaged across three representative fields. VEGF, CA IX, and HIF-1α expression was quantified as the histochemical score [H-score; H-score = Σ(PI × I), where PI is the percentage of positive cells and I is the staining intensity grade 0–3]. All quantitative analyses were independently performed by two investigators under blinded conditions, and the mean values were used for statistical analysis. Paired comparisons were made between pre- and post-perfusion tissue samples, and tumor tissue was compared with paired non-tumor liver tissue. Detailed information on all primary antibodies, including target antigens, gene symbols, UniProt accessions, theoretical molecular weights, cellular localization, and marker functions, is provided in Supplementary Table S1.

#### 5.3 Single-cell and single-nucleus transcriptomic analysis

Paired samples (pre-perfusion and post-perfusion) were collected from one representative discarded liver (Case 7). Case 7 was selected based on the following criteria: HBV-related cirrhosis with HCC, moderate tumor size (35 × 24 mm), stable hemodynamics during perfusion, and an etiology representative of the Chinese HCC patient population. Non-tumor liver tissue (fresh samples) was obtained by in vivo biopsy before perfusion and at the perfusion endpoint; single-cell suspensions were prepared by enzymatic digestion and subjected to 10× Genomics scRNA-seq. HCC tissue (surface tumor) was sampled before perfusion and at the perfusion endpoint, snap-frozen in liquid nitrogen, and subjected to 10× Genomics snRNA-seq following nuclear isolation. Raw data were processed with Cell Ranger (v7.0; 10× Genomics, USA), aligned to the human reference genome (GRCh38), and used to generate gene expression matrices. Quality control, dimensionality reduction, clustering, and differential gene analysis were performed using Seurat (v3.0; Satija Lab, USA). Procrustes configurational similarity analysis was performed using the vegan package (v2.6; Oksanen et al., University of Oulu, Finland) with symmetric rotation and 10,000 permutations. Inferred cell–cell communication analysis was performed using CellChat (v1.6; Jin et al., 2021). Analyses based on this single liver were considered exploratory and were not used to estimate inter-individual variability.

### 6. Preparation, characterization, and perfusion of pH-responsive nanomicelles

To demonstrate the application potential of the NMP platform in nanomedicine evaluation, pH-responsive composite nanomicelles were used as a proof-of-concept model to assess tumor-associated fluorescence enrichment in human HCC tissue.

#### 6.1 Preparation and characterization of nanomicelles

pH-responsive composite nanomicelles were fabricated via a self-assembly approach. Briefly, poly (ethylene glycol)-block-poly (ε-caprolactone) (PEG-b-PCL) and poly(ethylene glycol)-block-poly(β-amino ester) (PEG-b-PAE) were mixed at a mass ratio of 1:1 and dissolved in tetrahydrofuran (THF) to yield a total polymer concentration of 5 mg/mL. An aggregation-induced emission (AIE) luminogen, accounting for 10 wt% of the total polymer mass, was dissolved in THF or N, N-dimethylformamide (DMF) and then thoroughly blended with the as-prepared polymer solution. Under continuous magnetic stirring, the above mixture was added dropwise into 10-fold volume of acidic water (pH 5–6). After overnight stirring, the resulting colloidal dispersion was transferred into a dialysis membrane with a molecular weight cutoff (MWCO) of 3500 Da and dialyzed against phosphate-buffered saline (PBS) to remove residual organic solvents, affording the final AIE-labeled composite nanomicelles.

The nanomicelles exhibited a narrow size distribution with a hydrodynamic diameter (Dh) of approximately 94 nm, as determined by dynamic light scattering (DLS) (Fig. 3A). Zeta potential measurements further revealed a pronounced and reversible pH-responsive surface charge transition. The nanomicelles exhibited a negative zeta potential of approximately −12 mV at pH 7.4, which switched to approximately +10 mV upon acidification to pH 6.5 (Fig. 3B). When the pH was readjusted to 7.4, the zeta potential returned to approximately −9 mV, demonstrating the reversible pH-responsive charge-switching behavior of the nanomicelles.

**Fig. 3.**
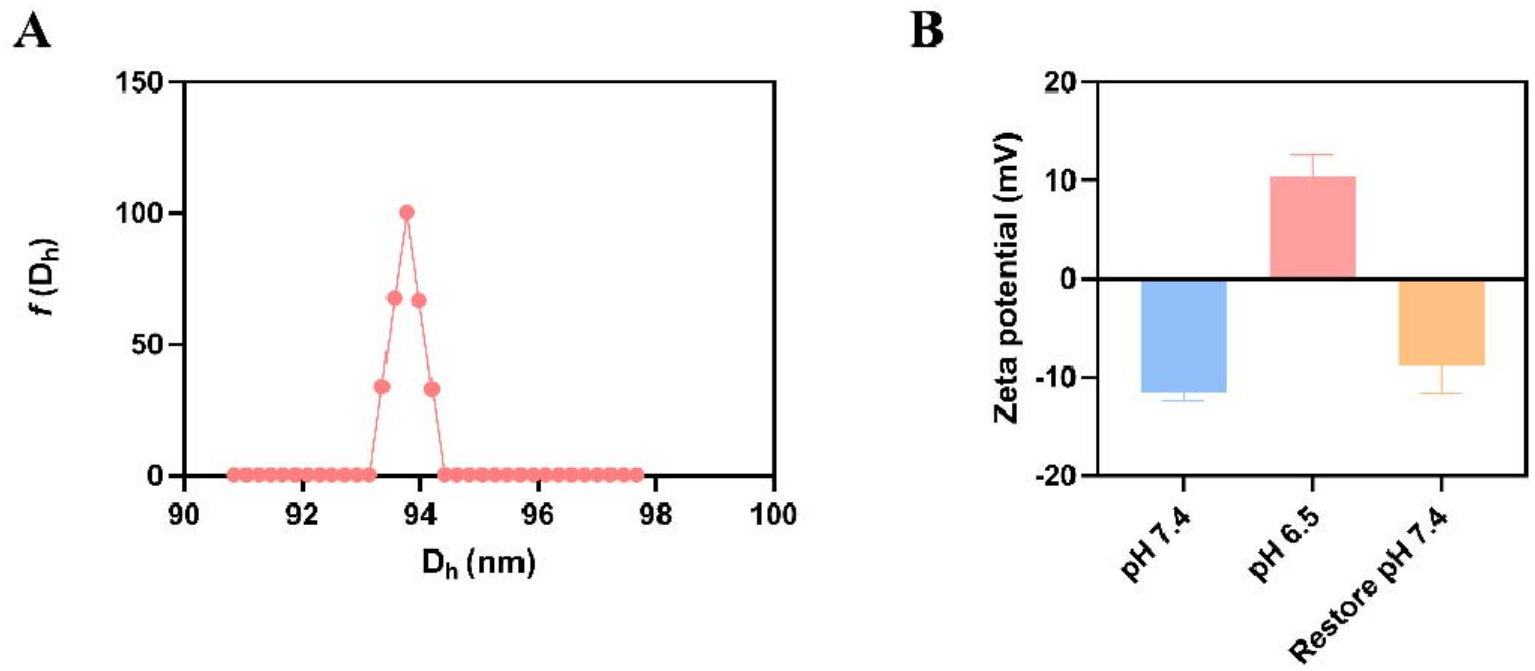
Physicochemical characterization and pH-responsive charge switching of the nanomicelles. (A) Hydrodynamic size distribution of the nanomicelles measured by DLS. (B) Zeta potentials of the nanomicelles at pH 7.4, after acidification to pH 6.5, and after readjustment to pH 7.4, demonstrating reversible pH-responsive surface charge switching.

#### 6.2 Preparation of non-pH-responsive micelle controls

Non-pH-responsive micelles were prepared using a self-assembly method identical to that used for the pH-responsive group, using pure PEG-b-PCL (without PEG-b-PAE) as the sole block copolymer. The copolymer was dissolved in tetrahydrofuran (5 mg/mL) and subjected to the same self-assembly, AIE labeling, and purification protocol. Pilot experiments indicated differences of <10% in particle size, PDI, and surface charge between the two micelle preparations. Because the formulations differed in polymer composition, these pilot comparisons were not considered proof of complete physicochemical or biological equivalence.

#### 6.3 Nanomicelle perfusion

After the NMP platform reached quality-control criteria, AIE-labeled pH-responsive composite nanomicelles (n = 4) or non-pH-responsive micelle controls (n = 4) were infused via the hepatic arterial cannula at a final perfusate concentration of 0.1 mg/mL. The perfusion duration was 4 h.

#### 6.4 Tumor-associated fluorescence enrichment assessment

At the perfusion endpoint, the liver was transferred to the in vivo imaging system (IVIS Spectrum, PerkinElmer, USA), and AIE fluorescence images were acquired (excitation 640 nm/emission 680 nm). In the imaging software, 5–8 regions of interest (ROIs) were delineated within the tumor (referenced to preoperative imaging), and 3–5 ROIs were delineated within the distal non-tumor liver tissue. A per-liver tumor-to-non-tumor (T/N) fluorescence intensity ratio was calculated and used for between-group analysis.

### 7. Statistical analysis

Continuous variables were summarized as mean ± standard deviation (SD) or median [interquartile range (IQR)] on the basis of the Shapiro–Wilk normality test. Hemodynamic, metabolic, and hepatic function time-course data were analyzed by descriptive statistics and visualized as repeated-measurement plots. For immunohistochemical quantitative analysis, paired pre- versus post-perfusion comparisons and tumor versus paired non-tumor tissue comparisons were performed using paired t-tests (normal distribution) or Wilcoxon signed-rank tests (non-normal distribution). These analyses tested for detectable differences and were not formal equivalence tests. Multiple comparisons were controlled for false discovery rate (FDR) using the Benjamini–Hochberg method, with significance reported as q-values. Configurational similarity of single-cell and single-nucleus transcriptome data from one liver was assessed by symmetric Procrustes analysis, with P values derived from 10,000 permutations; these analyses were considered exploratory. ICG elimination kinetic parameters and tissue fluorescence intensity were summarized using descriptive statistics. For nanomicelle experiments, the liver rather than the individual region of interest (ROI) was the experimental unit for between-group inference. ROI-level fluorescence intensities were summarized descriptively. Per-liver T/N ratios were compared between the pH-responsive nanomicelle group and non-pH-responsive micelle control group using Welch’s t-test, with Cohen’s d and the 95% confidence interval for the mean difference reported. Given the small sample size and non-random allocation, this comparison was considered exploratory. All statistical analyses were performed using GraphPad Prism (v9.0; GraphPad Software, USA) and R (v4.1; R Foundation for Statistical Computing, Austria). Statistical significance was defined as two-sided P < 0.05 or FDR q < 0.05.

## Results

### Patient baseline characteristics

A total of 11 patients with end-stage liver disease were enrolled (7 males, 4 females; mean age 53.7 ± 9.0 years), among whom 8 had concurrent HCC (Table 1). The etiology of cirrhosis encompassed HBV (n = 5), HCV (n = 2), ALD (n = 2), and MASH (n = 2). Among patients with HCC, Barcelona Clinic Liver Cancer (BCLC) stage A predominated (n = 7), one patient had stage B multifocal disease. Detailed baseline characteristics of all 11 patients are summarized in Table 1.

**Table 1.** Baseline characteristics of the 11 enrolled patients and perfusion parameters.

| **Characteristic** | **Value (n = 11)** |
|---|---|
| **Demographic and clinical characteristics** |  |
| Age (years), mean ± SD (range) | 53.7 ± 9.0 (35–65) |
| Sex, male/female | 7/4 |
| BMI (kg/m<sup>2</sup>), mean ± SD (range) | 22.1 ± 2.4 (18.6–26.8) |
| Etiology and HCC status, n (mutually exclusive categories) |  |
| HBV without HCC | 2 |
| HBV + HCC | 3 |
| HCV + HCC | 2 |
| ALD without HCC | 1 |
| ALD + HCC | 1 |
| MASH + HCC | 2 |
| Child–Pugh grade, A/B/C | 3/5/3 |
| MELD score, median (range) | 12.0 (7–27) |
| **Tumor characteristics (HCC patients, n = 8)** |  |
| Tumor number, solitary/multiple | 7/1 |
| Tumor size (mm), range | 10 × 8 to 45 × 40 |
| BCLC stage, A/B | 7/1 |
| **Perfusion operation parameters** |  |
| Intraoperative portal vein flow (mL/min), median (range) | 15.6 (7.3–38.5) |
| Intraoperative portal vein pressure (mmHg), mean ± SD (range) | 27.9 ± 7.0 (17–38) |
| Liver weight (g), median (range) | 930 (610–1340) |
| Time from clamping to portal reperfusion (min), median (range) | 3 (1–4) |
| Time from clamping to arterial reperfusion (min), median (range) | 7 (5–12) |
| Time from perfusion start to quality-control criteria met (min), median (range) | 120 (90–170) |
| Total perfusion duration (min), median (range) | 360 (330–410) |
| ICG group (n = 3) | 375, 380, 410 |
| pH-responsive nanomicelle group (n = 4) | 330, 340, 360, 390 |
| Non-pH-responsive micelle group (n = 4) | 340, 360, 360, 400 |

Abbreviations: ALD, alcoholic liver disease; BCLC, Barcelona Clinic Liver Cancer; BMI, body mass index; HBV, hepatitis B virus; HCC, hepatocellular carcinoma; HCV, hepatitis C virus; MELD, model for end-stage liver disease; MASH, metabolic dysfunction-associated steatohepatitis; SD, standard deviation

All 11 livers were included in the platform stability validation and immunohistochemical analyses. Three livers without HCC underwent ICG hepatobiliary handling assessment. The remaining eight HCC livers were allocated to either the pH-responsive nanomicelle group (n = 4) or the non-pH-responsive micelle control group (n = 4), with a nanomicelle perfusion duration of 4 h in both groups. One representative HBV-related cirrhotic liver with HCC (Case 7) was selected for single-cell RNA sequencing (scRNA-seq) and single-nucleus RNA sequencing (snRNA-seq) exploratory transcriptomic analysis. The sample allocation and experimental workflow are shown in Figure 1.

The two nanomicelle perfusion groups showed broadly similar distributions of age, body mass index (BMI), liver weight, and perfusion duration, although the small sample size precluded meaningful baseline equivalence testing. The median model for end-stage liver disease (MELD) score was higher in the pH-responsive group than in the control group (14 vs. 10.5), and the groups also differed in etiologic composition and BCLC stage distribution. These imbalances reflect non-random sequential allocation based on liver availability and represent potential confounders in this proof-of-concept comparison.

### Platform stability validation

To evaluate the ability of the NMP platform to maintain the physiological function of human end-stage liver disease-derived explanted livers, hemodynamic, metabolic, and hepatic function parameters were continuously monitored throughout the perfusion of all 11 livers (Fig. 4).

**Fig. 4.**
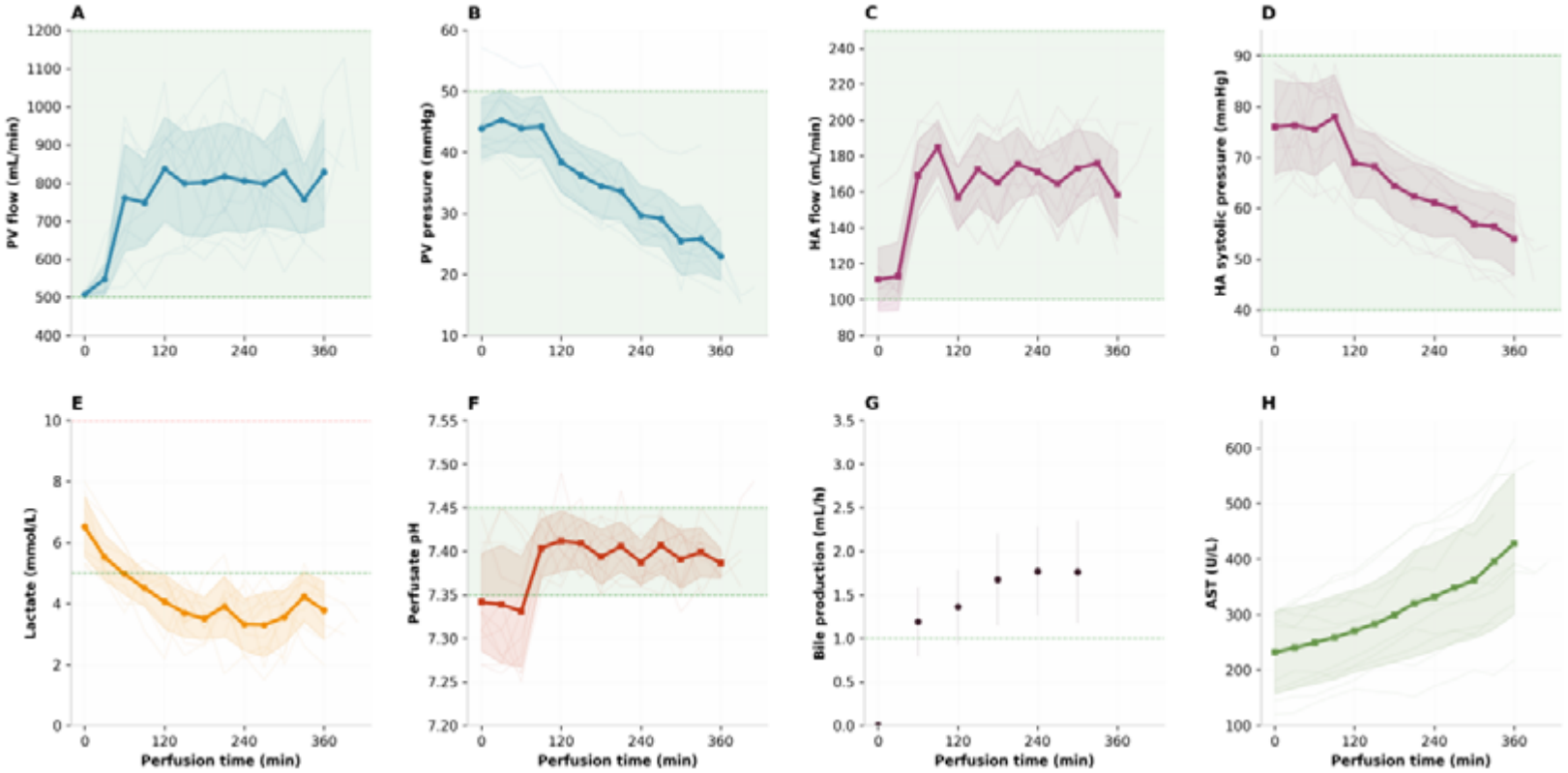
Platform Stability Validation During Normothermic Machine Perfusion (NMP) of Human End-Stage Liver Grafts (n = 11). (A–D) Hemodynamic parameters: portal vein (PV) flow (A), PV pressure (B), hepatic artery (HA) flow (C), and HA systolic pressure (D). Green shaded areas indicate target ranges. Thick lines and shaded bands represent means and SD, respectively; individual case trajectories are shown where visible. (E–H) Metabolic and liver function parameters: perfusate lactate (E), pH (F), bile production (G), and AST (H). Green dashed lines indicate quality control thresholds or target ranges. Mean ± SD curves are truncated at the last time point with ≥8 cases (A–F, H) or ≥11 cases (G) to avoid survivor bias. All 11 grafts achieved quality-control criteria within 90–170 min and completed the planned observation period.

Hemodynamic parameters. All explanted livers maintained portal and hepatic arterial perfusion throughout the observation period. Portal vein (PV) flow ranged from 500.0 to 1126.4 mL/min (target: 500–1200 mL/min), and hepatic artery (HA) flow ranged from 95.5 to 216.9 mL/min (target: 100–250 mL/min). Initial PV pressure was 43.9 ± 5.2 mmHg, decreasing to 23.8 ± 7.9 mmHg during perfusion; initial HA systolic pressure was 76.0 ± 9.7 mmHg, decreasing to 53.3 ± 7.1 mmHg during perfusion. Most measurements remained within the predefined target ranges, although HA flow transiently reached 95.5 mL/min, slightly below the target minimum (Fig. 4A–D).

Lactate clearance and pH control. Perfusate lactate levels were initially 6.51 ± 1.02 mmol/L, increased transiently during the first 30 min, and subsequently declined, falling below 5.0 mmol/L after 2 h and reaching 3.88 ± 0.92 mmol/L at the end of perfusion (Fig. 4E). Perfusate pH was targeted at 7.35–7.45; the observed overall range was 7.25–7.49, with fluctuations during sodium bicarbonate titration (Fig. 4F). Glucose levels were maintained at 5–15 mmol/L through exogenous infusion.

Bile production and liver enzyme changes. All explanted livers produced bile continuously, with bile output of 0.7–2.7 mL/h (Fig. 4G); values below 1 mL/h were accepted under the prespecified criterion of visible bile outflow. Perfusate aspartate aminotransferase (AST) and alanine aminotransferase (ALT) levels increased during the early perfusion phase. AST increased from 232.3 ± 77.2 U/L at baseline to 407.2 ± 133.8 U/L at the end of perfusion, corresponding to an average increase of approximately 28.5 U/L/h (Fig. 4H); thus, stability of liver enzyme levels was not demonstrated. All 11 included livers reached the experimental quality-control criteria within 90–170 min and completed the subsequent 4-h observation period. These findings support short-term perfusion feasibility but do not establish complete preservation of hepatic function.

### Platform fidelity validation

We next characterized histological and molecular features before and after NMP using histopathology, immunohistochemistry, and exploratory single-cell and single-nucleus transcriptomics.

Histopathology. Tumor tissue and adjacent non-tumor liver tissue were collected at the end of perfusion and subjected to hematoxylin and eosin (H&E) staining (n = 11). All samples showed intact cellular morphology, with necrotic area <10% and scattered apoptotic cells; no large areas of coagulative necrosis were observed (Fig. 5A).

**Fig. 5.**
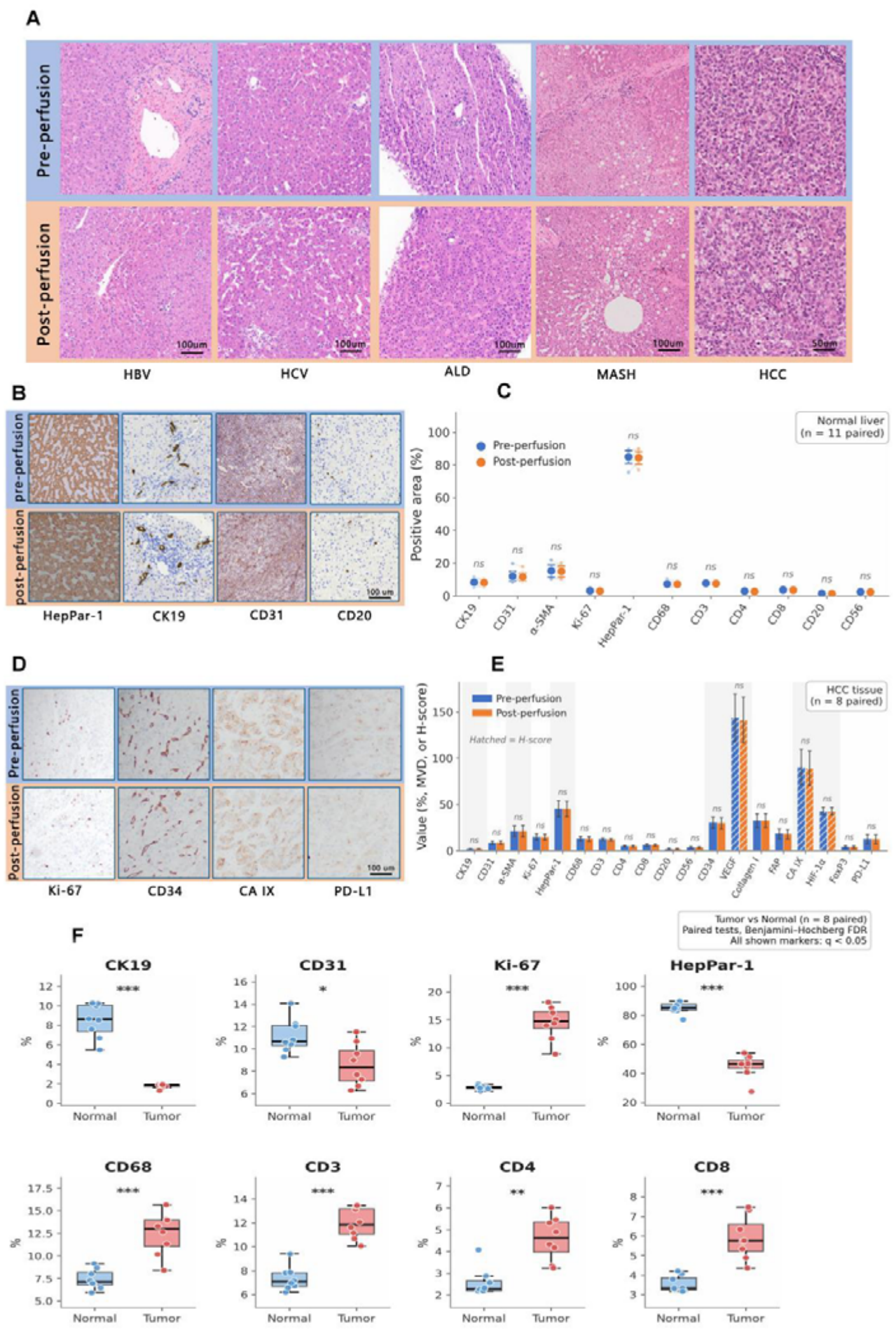
Histological and Immunophenotypic Features Before and After Human NMP. (A) Representative H&E staining of liver tissue across five disease categories (HBV, HCV, ALD, MASH, and HCC) at pre- and post-perfusion. Scale bars, 100 μm (HBV, HCV, ALD, and MASH) and 50 μm (HCC). (B, D) Representative immunohistochemistry images of non-tumor liver (B: HepPar-1, CK19, CD31, and CD20) and HCC (D: Ki-67, CD34, CA IX, and PD-L1) tissues at pre- and post-perfusion. Scale bars, 100 μm. (C, E) Quantitative analysis of 11 non-tumor liver markers (C, n = 11) and 19 tumor microenvironment markers (E, n = 8), grouped by functional category. Hatched bars indicate H-score. No statistically significant pre- versus post-perfusion differences were detected (all FDR q > 0.05); these comparisons were not formal equivalence tests. (F) Comparative analysis of tumor versus paired non-tumor liver tissues (n = 8). Data are presented as box plots with individual data points overlaid. Statistical comparisons were performed using paired t-tests or Wilcoxon signed-rank tests with Benjamini–Hochberg FDR correction. *q < 0.05, **q < 0.01, ***q < 0.001.

Immunohistochemistry. In non-tumor liver tissue (n = 11, paired design), no statistically significant differences were detected between the start and end of perfusion for the 11 markers assessed (Fig. 5B, C), including hepatocytes (HepPar-1: 84.95% ± 3.88% vs. 84.42% ± 3.70%), endothelial cells (CD31: 11.96% ± 2.92% vs. 11.57% ± 2.51%), and immune cell subsets (CD3/CD4/CD8/CD20/CD56) [all false discovery rate (FDR) q > 0.05]. In HCC tissue (n = 8, paired design), no statistically significant pre- versus post-perfusion differences were detected for the 19 tumor microenvironment markers (Fig. 5D, E), including markers of angiogenesis [CD34–microvessel density (MVD) and vascular endothelial growth factor (VEGF)], stromal deposition [collagen I and fibroblast activation protein-α (FAP)], hypoxic metabolism [carbonic anhydrase IX (CA IX) and hypoxia-inducible factor-1α (HIF-1α)], and immune checkpoints [programmed death-ligand 1 (PD-L1) and forkhead box P3 (FoxP3)] (all FDR q > 0.05). These non-significant results do not establish equivalence or exclude biologically relevant changes. Paired comparisons between tumor and matched non-tumor liver tissues (n = 8) revealed differences in Ki-67 (14.71% ± 3.27% vs. 2.81% ± 0.37%, q < 0.0001), HepPar-1 (45.34% ± 8.57% vs. 85.07% ± 4.07%, q < 0.0001), CD68 (12.83% ± 2.26% vs. 7.43% ± 1.11%, q = 0.0007), CK19 (1.81% ± 0.28% vs. 8.44% ± 1.76%, q = 0.0001), CD8 (6.04% ± 1.26% vs. 3.54% ± 0.42%, q = 0.0018), CD4 (4.81% ± 0.85% vs. 2.58% ± 0.65%, q = 0.0066), CD3 (12.31% ± 1.34% vs. 7.35% ± 1.02%, q = 0.0007), and CD31 (8.55% ± 1.93% vs. 11.18% ± 1.54%, q = 0.024) (Fig. 5F). Detailed quantitative data are provided in Supplementary Table S3.

Exploratory single-case transcriptomic analysis. Paired tissue samples from one HBV-related cirrhotic liver with HCC (Case 7) were subjected to 10× Genomics sequencing, with scRNA-seq performed on non-tumor liver tissue and snRNA-seq performed on HCC tissue. UMAP visualization showed overall overlap of annotated cell subsets before and after perfusion (Fig. 6A, B). Procrustes analysis of the displayed configurations showed high concordance (r = 0.999, P = 1 × 10⁻; Fig. 6C). Except for a decrease in secretory cholangiocyte-like cells, changes in the proportions of major cell types—including hepatocytes, endothelial cells, myeloid cells, and T/NK cells—were <5% (Fig. 6D). Gene set enrichment analysis (GSEA) showed enrichment of the NF-κB-related gene set (HALLMARK_TNFA_SIGNALING_VIA_NFKB) after perfusion, consistent with an ischemia–reperfusion stress response (Fig. 6E). Subgroup visualization showed similar proportions of macrophages and dendritic cells within myeloid cells before and after perfusion (Fig. 6F). CellChat analysis inferred broadly similar cell–cell communication network topologies and shared highly ranked ligand–receptor pairs before and after perfusion (Fig. 6G, H). Because these data derive from one liver, they illustrate molecular changes in this case and do not establish generalizable transcriptomic equivalence.

**Fig. 6.**
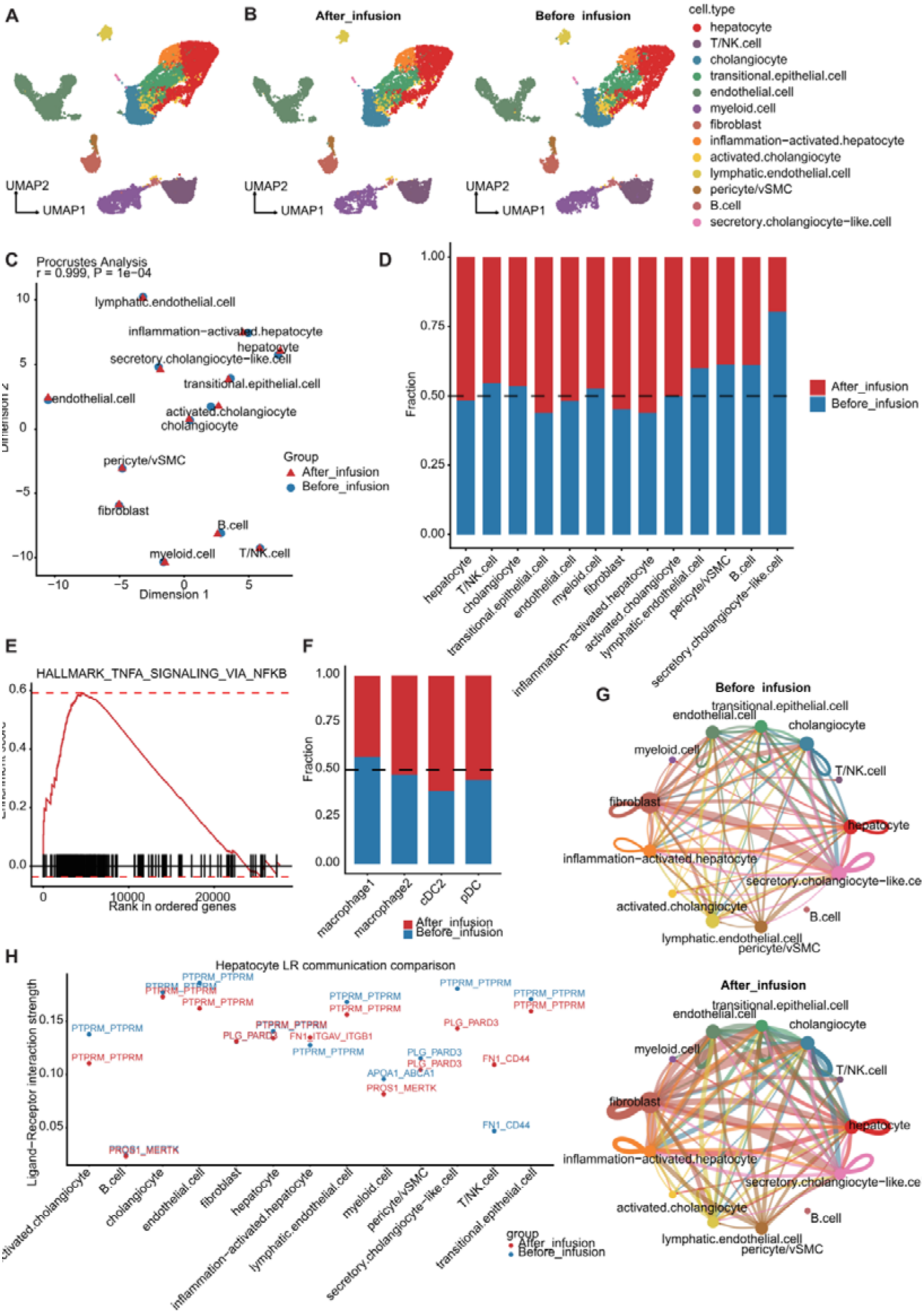
Exploratory Single-Case Transcriptomic Analysis of Human NMP. (A) UMAP visualization of cell types identified from scRNA-seq (non-tumor liver) and snRNA-seq (HCC) of an HBV + HCC liver (Case 7). (B) Split UMAP showing cell subpopulations before and after perfusion. (C) Procrustes analysis quantifying configurational similarity between pre- and post-perfusion samples (r = 0.999, P = 1 × 10⁻□). (D) Proportions of major cell types before and after perfusion. (E) GSEA enrichment plot showing enrichment of NF-κB-related signaling (HALLMARK_TNFA_SIGNALING_VIA_NFKB) after perfusion. (F) Subpopulation analysis of myeloid cells showing proportions of macrophages and dendritic cells (DC). (G) CellChat-inferred cell–cell communication networks before and after perfusion. (H) Comparison of inferred ligand–receptor pairs from hepatocytes to other cell types. All panels represent one liver and are exploratory.

### Hepatobiliary handling assessment using ICG perfusion

To assess hepatobiliary handling in the NMP system, ICG perfusion experiments were performed in three explanted cirrhotic livers without HCC (Case 1, ALD; Case 2, HBV; Case 6, HBV).

ICG clearance kinetics. Once the NMP platform reached quality-control criteria, ICG was administered via the venous return circuit (25 mg). Perfusate ICG concentration decreased in a biphasic manner over time—an initial rapid distribution phase was followed by a terminal elimination phase (Fig. 7A). The ICG clearance kinetic parameters for the three discarded livers were as follows: t1/2: 48.3 min, 69.9 min, and 78.6 min (mean ± SD: 65.6 ± 15.6 min); clearance (CL): 121.9 mL/min, 59.1 mL/min, and 58.4 mL/min (mean ± SD: 79.8 ± 36.5 mL/min); and 15-min retention rate (R15): 31.7%, 49.0%, and 44.6% (mean ± SD: 41.8 ± 9.0%). The ICG clearance curve for a representative discarded cirrhotic liver (Case 6) showed characteristic delayed excretion (Fig. 7B).

**Fig. 7.**
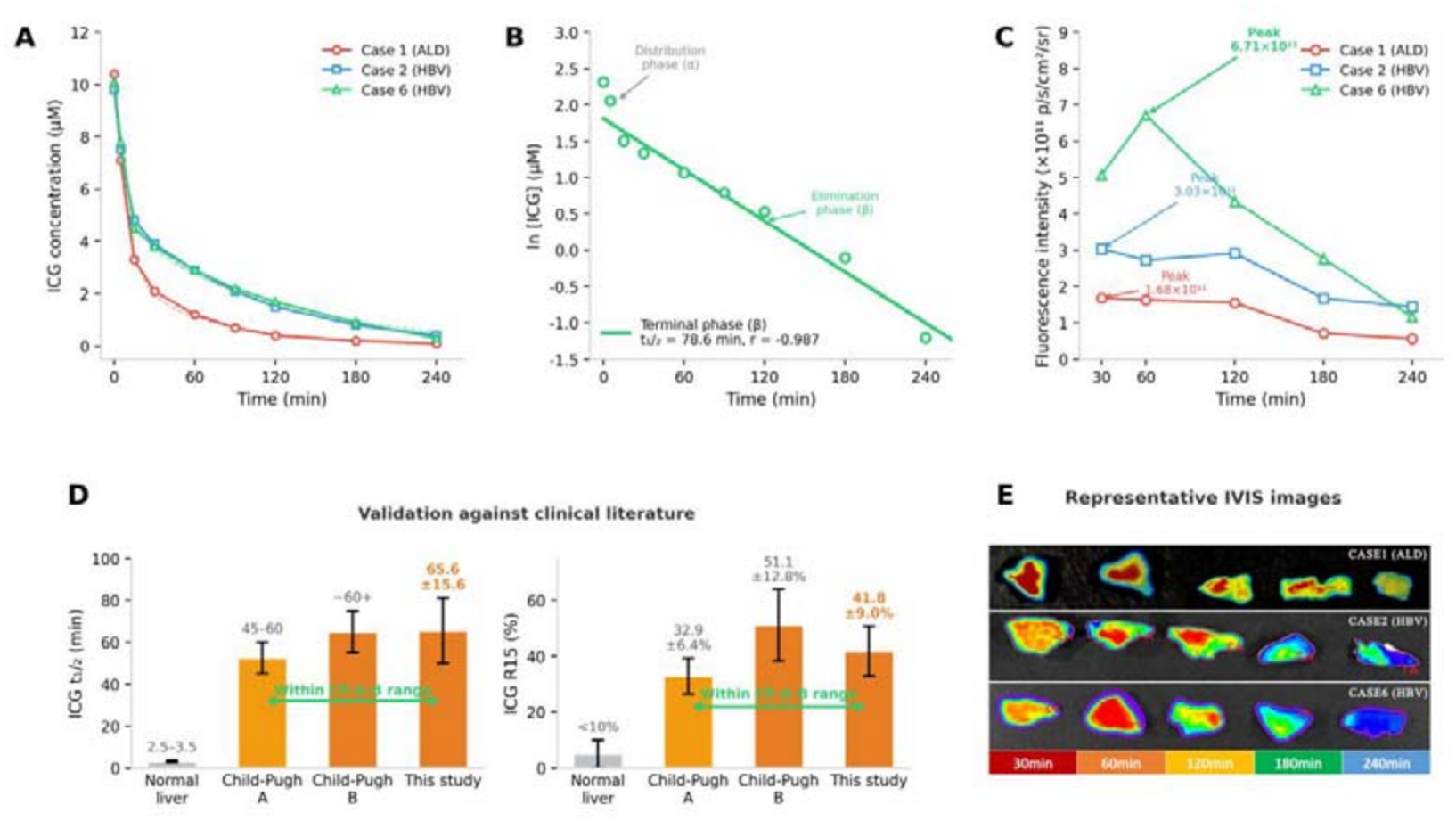
ICG Clearance Kinetics and Tissue Distribution in Ex Vivo Cirrhotic Livers (n = 3). (A) Perfusate ICG concentration–time curves following a 25-mg bolus, with biexponential fits (dashed lines). (B) Case 6 biexponential analysis showing distribution (α, grey) and terminal elimination (β, green) phases; t₁/₂ = 78.6 min (r = −0.987). (C) IVIS tissue fluorescence intensity in non-tumor liver wedge biopsies; peaks: 1.68 × 10¹¹ (Case 1, 30 min), 3.03 × 10¹¹ (Case 2, 30 min), and 6.71 × 10¹¹ (Case 6, 60 min) p/s/cm²/sr. (D) Descriptive comparison with published clinical values. The literature means and SD are shown for context and do not constitute reference intervals or paired in vivo validation. Error bars, SD. (E) Representative IVIS pseudocolor images from Cases 1, 2, and 6 at 30, 60, 120, 180, and 240 min.

ICG tissue distribution. Wedge biopsies of non-tumor liver tissue were collected at 30, 60, 120, 180, and 240 min after injection, and fluorescence images were acquired using an in vivo imaging system (IVIS; excitation 745 nm/emission 800 nm). ICG fluorescence intensity peaked at 30–60 min after injection and subsequently declined, consistent with measurable hepatic uptake and clearance in the ex vivo system (Fig. 7C). The peak fluorescence intensities for the three explanted livers were 1.68 × 10¹¹, 3.03 × 10¹¹, and 6.71 × 10¹¹ photons/s/cm²/sr (mean ± SD: 3.81 × 10¹¹ ± 2.60 × 10¹¹ photons/s/cm²/sr), with peak times at 30, 30, and 60 min, respectively. Representative IVIS images showed the dynamic distribution of ICG fluorescence in hepatic tissue (Fig. 7E).

Descriptive comparison with published values. Reported ICG half-life is approximately 3–4 min in healthy individuals and can be substantially prolonged in patients with liver disease[11]. In normal liver function, R15 is <10%[11], whereas published values for Child–Pugh grade A and B cirrhosis include R15 means of 32.9% ± 6.4% and 51.1% ± 12.8%, respectively[12]. The three explanted cirrhotic livers showed delayed ICG clearance (t₁/₂ = 65.6 ± 15.6 min; R15 = 41.8 ± 9.0%) relative to reported values for normal liver function (Fig. 7D). However, differences in perfusate composition, circuit volume, liver mass, sampling, and the absence of paired in vivo measurements preclude direct assignment of an in vivo Child–Pugh phenotype from these ex vivo data.

### Proof-of-concept application of pH-responsive nanomicelles

Following the ICG characterization experiments, we evaluated the feasibility of using the platform for comparative nanocarrier distribution assessment. Eight explanted cirrhotic livers with HCC were allocated to either the pH-responsive nanomicelle group (n = 4) or the non-pH-responsive micelle control group (n = 4), and ex vivo IVIS fluorescence imaging was performed after 4 h of hepatic artery perfusion. Representative images from Case 4 (HCV-related cirrhosis with HCC, pH-responsive group) showed greater tumor-associated AIE fluorescence than adjacent non-tumor tissue, whereas weaker fluorescence was observed in the illustrated control liver (Case 11, HCV-related cirrhosis with HCC) (Fig. 8A). These representative images illustrate individual cases and do not replace the case-level quantitative analysis.

**Fig. 8.**
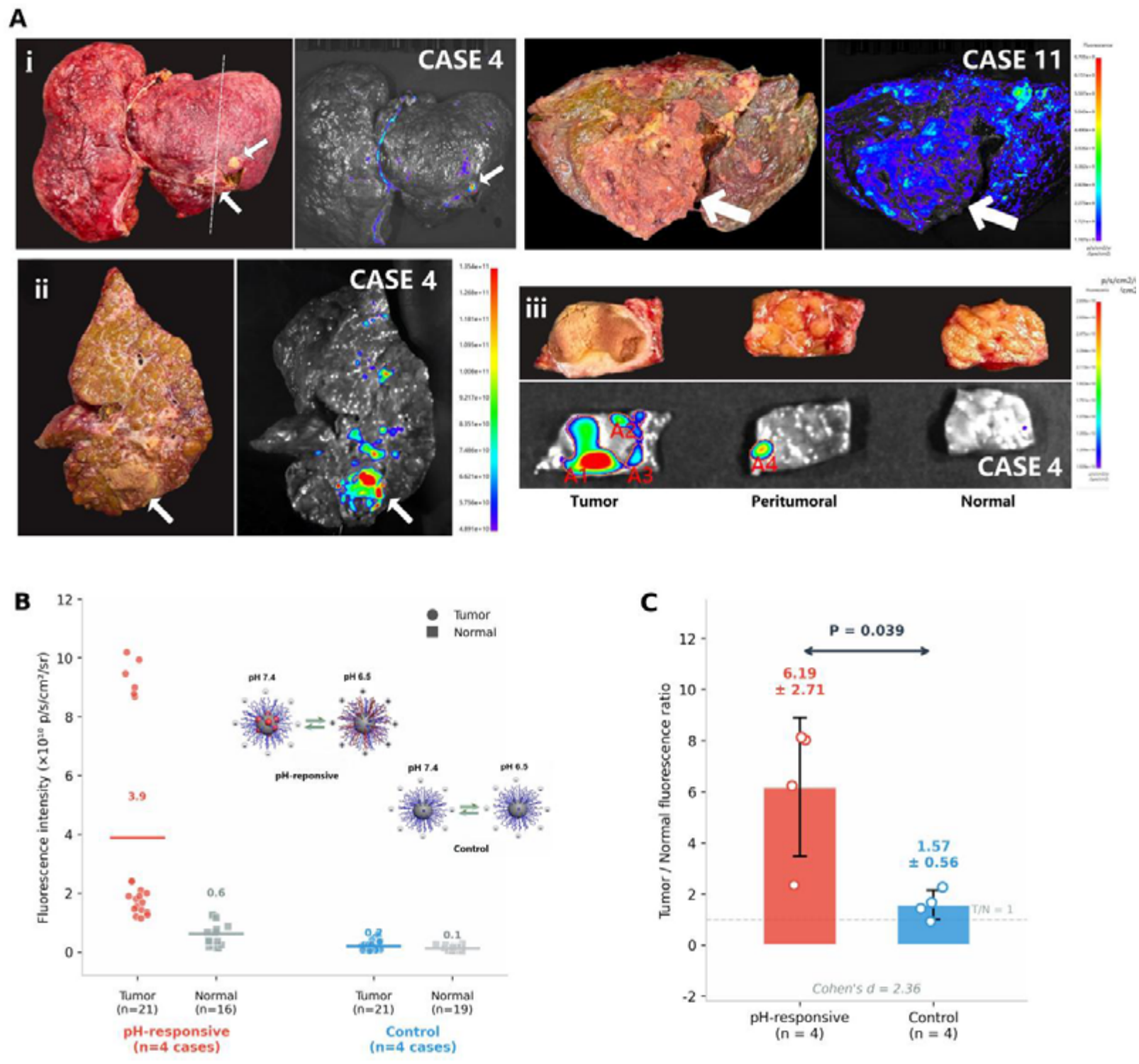
Tumor-Associated Nanomicelle Fluorescence Enrichment in Human Hepatocellular Carcinoma. (A) Representative ex vivo IVIS images of Case 4 (HCV + HCC, pH-responsive group) and Case 11 (HCV + HCC, control group). (i) Whole-liver view showing tumor location (arrow) and AIE fluorescence overlay; (ii) cross-sectional view showing intratumoral fluorescence (arrow); and (iii) tissue blocks from tumor (T), peritumoral (P), and non-tumor (N) regions. (B) Individual ROI fluorescence intensities from all cases. pH-responsive group (tumor, 21 ROIs; non-tumor, 16 ROIs) and control group (tumor, 21 ROIs; non-tumor, 19 ROIs). Horizontal lines indicate means. ROIs are nested within four livers per group and are not independent biological replicates. Center: Schematic of the proposed pH-responsive micelle destabilization and charge reversal in an acidic tumor microenvironment (pH 6.5) versus stable control micelles. (C) Per-liver tumor-to-non-tumor (T/N) fluorescence ratios. pH-responsive: 6.19 ± 2.71; control: 1.57 ± 0.56. Open circles, individual livers (n = 4 per group). P = 0.039 (Welch t-test), Cohen’s d = 2.36; mean difference 4.61, 95% confidence interval 0.40–8.82. Dashed line, T/N = 1.

At the ROI level, the mean fluorescence intensity of 21 tumor ROIs in the pH-responsive group was (3.90 ± 3.41) × 10¹ photons/s/cm²/sr, compared with (0.64 ± 0.50) × 10¹ photons/s/cm²/sr for 16 non-tumor liver ROIs. In the control group, the corresponding values were (0.15 ± 0.14) × 10¹ and (0.10 ± 0.08) × 10¹ photons/s/cm²/sr for 21 tumor and 19 non-tumor ROIs, respectively (Fig. 8B). These ROI-level summaries are descriptive because multiple ROIs within one liver are not independent biological replicates.

The pH-responsive nanomicelle group showed a per-liver T/N ratio of 6.19 ± 2.71 (median: 7.14; range: 2.34–8.13), whereas the non-pH-responsive micelle control group showed a ratio of 1.57 ± 0.56 (median: 1.55; range: 0.92–2.27). The exploratory between-group comparison yielded a mean difference of 4.61 (95% confidence interval, 0.40–8.82; Welch t-test, P = 0.039; Cohen’s d = 2.36), with an approximately 3.9-fold higher mean T/N ratio in the pH-responsive group (Fig. 8C). Given the four livers per group and non-random allocation, this result should be interpreted as preliminary and sensitive to individual observations. In the control group, Case 8 (HBV-related cirrhosis with HCC) had a T/N ratio of 0.92, illustrating inter-liver variability in tumor-associated fluorescence. The individual T/N ratios and corresponding clinical parameters for all eight HCC-containing patients are summarized in Table 2.

**Table 2.** Case-level nanomicelle fluorescence enrichment data in HCC-containing patients.

| Case ID | Group | Etiology | BCLC | Tumor size (mm) | T/N ratio |
|---|---|---|---|---|---|
| 3 | pH-responsive | MASH | A | 25 × 15 | 2.34 |
| 4 | pH-responsive | HCV | B | 32 × 30 (larger lesion)<br>10 × 8 (smaller lesion) | 8.03 |
| 5 | pH-responsive | ALD | A | 35 × 28 | 8.13 |
| 7 | pH-responsive | HBV | A | 35 × 24 | 6.24 |
| 8 | Control | HBV | A | 30 × 30 | 0.92 |
| 9 | Control | HBV | A | 20 × 20 | 2.27 |
| 10 | Control | MASH | A | 25 × 25 | 1.43 |
| 11 | Control | HCV | A | 45 × 40 | 1.67 |

**Note: Per-liver T/N ratios and key clinical parameters are shown for all eight HCC-containing cases.**
**Abbreviations:** ALD, alcoholic liver disease; BCLC, Barcelona Clinic Liver Cancer; HBV, hepatitis B virus; HCC, hepatocellular carcinoma; HCV, hepatitis C virus.

## Discussion

This study demonstrates the feasibility of short-term ex vivo NMP using human explanted livers across four end-stage liver disease etiologies. By combining hemodynamic monitoring, histology, immunohistochemistry, ICG handling, exploratory transcriptomics, and controlled nanomicelle perfusion, we show that this whole-organ system can support multidimensional assessment of nanocarrier distribution while retaining the native cirrhotic and HCC tissue context. The principal finding is a higher tumor-to-non-tumor fluorescence ratio after pH-responsive than non-pH-responsive micelle perfusion. These data provide human-tissue proof of concept, but they do not yet establish generalizable tissue equivalence, a pH-dependent targeting mechanism, or clinical predictive validity.

Short-term perfusion across multiple etiologies. The included explanted livers maintained perfusion, lactate clearance, and bile production during the observation period, encompassing HBV, HCV, ALD, and MASH backgrounds. These findings are consistent with previous reports of ex vivo perfusion of end-stage diseased livers[5, 6] and extend the feasibility assessment to multiple etiologies within one experimental workflow. Nevertheless, the observed HA flow and pH excursions, bile output below 1 mL/h in some instances, and progressive AST increase indicate that physiological preservation was incomplete. The quality-control criteria used here standardized experimental initiation but were not validated for transplant decision-making or for predicting drug-response outcomes. Future studies should report all screened and failed preparations and evaluate etiology-specific trajectories rather than relying only on pooled summaries.

Histological and exploratory transcriptomic characterization. No statistically significant pre- versus post-perfusion differences were detected for the measured immunohistochemical markers; however, the sample sizes and study design do not support a claim of formal equivalence. In one HCC-containing liver, single-cell and single-nucleus analyses showed similar annotated cellular configurations before and after perfusion, together with enrichment of an NF-κB-related stress gene set. These observations are compatible with preserved broad cellular architecture accompanied by ischemia–reperfusion-associated transcriptional responses[13, 14]. Because the transcriptomic analysis involved a single liver and UMAP-based configurations are not independent validation endpoints, additional cases and complementary analyses are required before generalizing these findings.

ICG as an assessment of hepatobiliary handling. ICG primarily probes hepatic uptake and biliary excretion rather than providing a general measure of drug-metabolizing enzyme activity. The three non-HCC cirrhotic livers showed measurable ICG clearance and tissue fluorescence kinetics ex vivo, supporting the feasibility of assessing hepatobiliary handling in this system[11, 15]. However, comparison with published clinical values does not establish preservation of an individual patient’s in vivo metabolic phenotype. Circuit volume, perfusate composition, liver mass, flow, and sampling procedures can all influence the derived kinetic parameters.

Accordingly, the ICG experiments should be interpreted as functional characterization rather than validation of clinical drug metabolism or of the platform’s predictive validity. Future work should include complete pharmacokinetic model reporting, calibration in the actual perfusate matrix, measurement of biliary ICG excretion, and, where feasible, paired in vivo–ex vivo assessment. Broader claims regarding drug metabolism would require additional probe substrates and metabolic endpoints.

Exploratory evaluation of pH-responsive nanomicelles in human HCC. The pH-responsive group showed a higher per-liver T/N fluorescence ratio than the non-pH-responsive control group. This finding demonstrates the feasibility of controlled nanocarrier comparisons in intact human HCC-bearing cirrhotic livers. However, fluorescence enrichment alone does not identify the underlying mechanism or demonstrate drug release, intracellular delivery, or therapeutic efficacy. Direct comparisons with enrichment ratios reported in animal models or in human renal tumor perfusion[7] are also limited by differences in formulation, tissue, imaging, and calculation methods.

Case 8 in the control group had a T/N ratio below 1, illustrating the variability observed in this small series. This observation is compatible with heterogeneous nanocarrier distribution but does not, by itself, establish EPR failure or identify its cause. Likewise, T/N ratios above 2 in all four pH-responsive cases do not demonstrate that enrichment was independent of vascular or EPR-related effects. Polymer composition, regional perfusion, extracellular pH, stromal barriers, fluorescence labeling, and micelle stability may all contribute to the observed differences. Therefore, the present controlled comparison should be interpreted as preliminary evidence of differential tumor-associated fluorescence rather than direct proof of pH-responsive active targeting[10, 16, 17].

Inter-liver heterogeneity and potential mechanisms. The pH-responsive group showed substantial variability in T/N ratios (range 2.34–8.13; coefficient of variation = 43.8%). Tumor extracellular pH, glycolytic activity, hypoxia, vascular permeability, interstitial pressure, and extracellular matrix deposition are plausible contributors to such variability[18–21]. However, these factors were not directly tested as determinants of enrichment in the present study. Future analyses should combine direct regional pH and perfusion measurements with spatially registered histology and formulation quantification to distinguish pH-responsive effects from vascular and stromal influences.

Comparison with existing preclinical models. Whole-organ human NMP complements cell, organoid, organ-on-chip, and animal models by retaining native vascular architecture, hemodynamics, extracellular matrix, and multicellular interactions[22, 23]. Recent human liver NMP studies have further demonstrated its utility for tumor modeling and multi-omic profiling, including single-cell and spatial analyses of colorectal cancer liver metastases[8], and for preclinical evaluation of adeno-associated virus vectors[24, 25]. The distinct contribution of the present study is the exploratory comparison of pH-responsive and non-pH-responsive nanomicelles in HCC arising within human cirrhotic livers. Its value lies in adding a human whole-organ distribution model to the preclinical toolkit, rather than replacing established models or demonstrating clinical prediction.

Study limitations. This proof-of-concept study has several important limitations. First, the nanomicelle comparison included only four livers per group, used non-random alternating allocation, and exhibited between-group imbalances in MELD score, etiologic composition, and BCLC stage. The single concentration and perfusion duration further limit generalizability. Second, ROIs within a liver are correlated measurements, and the primary inference therefore relies on only four independent observations per group. Third, the two formulations differed in polymer composition, and the study did not include a free-luminogen control, direct tumor pH measurement, regional perfusion assessment, or orthogonal quantification of intact micelles. Semi-quantitative AIE fluorescence cannot distinguish intact carriers from dissociated fluorophore or establish absolute drug concentrations. Fourth, the transcriptomic analyses were based on one liver and used different platforms for non-tumor and tumor tissues, precluding estimation of inter-individual reproducibility. Fifth, non-significant immunohistochemical comparisons do not establish equivalence, and the exclusion of preparations that failed quality control may introduce selection bias. Finally, the ICG experiments lacked paired in vivo measurements and addressed hepatobiliary handling rather than broad drug metabolism. These limitations constrain mechanistic, translational, and cross-etiology inference.

Next steps. Priority experiments include independent replication with prospectively justified group sizes and improved allocation control; complete side-by-side formulation characterization, including fluorescence loading and stability in perfusate; free-luminogen controls and orthogonal carrier quantification; direct tumor pH and regional perfusion measurements; and spatially registered histological validation. Dose–response and time-course studies using drug-loaded micelles will be required to evaluate pharmacological efficacy and toxicity. Deposition of sequencing data, analysis code, and case-level source data will be essential for independent verification and reuse.

## Conclusion

In summary, short-term NMP of human explanted end-stage diseased livers is feasible across several etiologies and enables controlled assessment of nanocarrier distribution in intact HCC-bearing cirrhotic tissue. pH-responsive micelles showed greater tumor-associated fluorescence enrichment than non-pH-responsive micelles in this exploratory eight-liver comparison. The platform should therefore be regarded as a complementary human whole-organ research model whose mechanistic and predictive validity remains to be established through larger controlled studies, direct microenvironmental measurements, orthogonal quantification, and pharmacological endpoints.

## Supporting information

Supplementary_Table_2abc

## Data Availability

All data produced in the present study are available upon reasonable request to the authors.

## Acknowledgment

This work was supported by the Haihe Laboratory of Cell Ecosystem Innovation Fund (HH26KYZX0030), the Tianjin Key Medical Discipline Construction Project (TJYXZDXK-3-006A-1) and the Special Project for High-Quality Development of Manufacturing Industry in Tianjin (25ZGSSSS00070).

## Author Contributions

Jisan Sun, Chiyi Chen and Kunning Zhang contributed equally to this work and share first authorship. Jisan Sun performed the experiments and drafted the manuscript; Chiyi Chen designed the study and revised the manuscript; Kunning Zhang performed data analysis; Mengchen Xu and Feihe Ma contributed to methodology development and validation; Qiming Zheng performed data curation and visualization; Yan Xie, Wenjie Wu, Zhoubo Guo and Zhenglu Wang contributed resources and supervision; Linqi Shi and Wentao Jiang conceived and supervised the study, acquired funding, and critically revised the manuscript. All authors reviewed and approved the final manuscript.

## Competing Interests

The authors declare no competing interests.

## Code Availability

No previously unreported custom computer code or mathematical algorithm was developed in this study. The R scripts used for data analysis are available from the corresponding author on reasonable request.

## Ethics Approval

This study protocol was approved by the Institutional Review Board of Tianjin First Central Hospital (approval number: KYAP2025-167; approval date: 15 November 2025). All patients provided written informed consent, explicitly authorizing the use of resected discarded livers for scientific research.

## Supplementary Information

Supplementary Tables S1 (basic information of primary antibodies used for immunohistochemistry), S2 (ICG clearance kinetics and tissue distribution data), and S3 (quantitative immunohistochemistry data for normal liver and HCC tissues) are available online.

## Notes

### Competing Interest Statement

The authors have declared no competing interest.

### Author Declarations

The Institutional Review Board of Tianjin First Central Hospital gave ethical approval for this work (approval number: KYAP2025-167; approval date).

