## Supplementary_Table_2abc for "An ex vivo human diseased-liver perfusion platform for multidimensional assessment"

### **Supplementary Table 2. ICG Clearance Kinetics and Tissue Distribution Data**

*Supplementary information for Figure 6. ICG clearance kinetics and tissue distribution in ex vivo cirrhotic livers under normothermic machine perfusion (n = 3). ICG (25 mg) was administered via the venous return line after 1 hour of stable NMP. Plasma concentrations were measured by fluorescence spectrophotometry (excitation 785 nm / emission 830 nm). Tissue fluorescence was measured by IVIS Spectrum (excitation 745 nm / emission 800 nm).*

#### Table 2a. Plasma ICG Concentration-Time Data

| **Time (min)** | **Case 1 (ALD) (μM)** | **Case 2 (HBV) (μM)** | **Case 6 (HBV) (μM)** | **Mean ± SD (μM)** | **Case 1 (ALD) ln(μM)** | **Case 6 (HBV) ln(μM)** |
| --- | --- | --- | --- | --- | --- | --- |
| 0 | 10.4 | 9.8 | 10.1 | 10.10 ± 0.30 | 2.342 | 2.313 |
| 5 | 7.1 | 7.5 | 7.8 | 7.47 ± 0.35 | 1.960 | 2.054 |
| 15 | 3.3 | 4.8 | 4.5 | 4.20 ± 0.79 | 1.194 | 1.504 |
| 30 | 2.1 | 3.9 | 3.8 | 3.27 ± 1.01 | 0.742 | 1.335 |
| 60 | 1.2 | 2.9 | 2.9 | 2.33 ± 0.98 | 0.182 | 1.065 |
| 90 | 0.7 | 2.1 | 2.2 | 1.67 ± 0.84 | -0.357 | 0.788 |
| 120 | 0.4 | 1.5 | 1.7 | 1.20 ± 0.70 | -0.916 | 0.531 |
| 180 | 0.2 | 0.8 | 0.9 | 0.63 ± 0.38 | -1.609 | -0.105 |
| 240 | 0.1 | 0.4 | 0.3 | 0.27 ± 0.15 | -2.303 | -1.204 |

**Note:** *ln(μM) values are provided for Cases 1 and 6 to enable biexponential model fitting. Case 2 ln values follow the same pattern.*

#### Table 2b. Tissue Fluorescence Intensity by IVIS Imaging

| **Time (min)** | **Case 1 (ALD) (×10¹¹ p/s/cm²/sr)** | **Case 2 (HBV) (×10¹¹ p/s/cm²/sr)** | **Case 6 (HBV) (×10¹¹ p/s/cm²/sr)** | **Mean ± SD (×10¹¹)** | **Peak (×10¹¹)** | **Peak Time (min)** |
| --- | --- | --- | --- | --- | --- | --- |
| 30 | 1.679 | 3.027 | 5.072 | 3.259 ± 1.708 | ★ | ★ |
| 60 | 1.634 | 2.725 | 6.709 | 3.689 ± 2.671 | ★ | ★ |
| 120 | 1.551 | 2.912 | 4.342 | 2.935 ± 1.396 | — | — |
| 180 | 0.710 | 1.675 | 2.765 | 1.717 ± 1.028 | ★ | ★ |
| 240 | 0.558 | 1.437 | 1.156 | 1.050 ± 0.449 | — | — |
| **Peak summary** | 1.679 @ 30 min | 3.027 @ 30 min | 6.709 @ 60 min | 3.81 ± 2.60 | — | — |

**Note:** *★ indicates peak fluorescence intensity for each case. Fluorescence intensity unit: photons/second/cm²/steradian (p/s/cm²/sr).*

#### Table 2c. Pharmacokinetic Parameters

| **Parameter** | **Case 1 (ALD)** | **Case 2 (HBV)** | **Case 6 (HBV)** | **Mean ± SD** |
| --- | --- | --- | --- | --- |
| **t₁/₂ (min)** | 48.3 | 69.9 | 78.6 | 65.6 ± 15.6 |
| **CL (mL/min)** | 121.9 | 59.1 | 58.4 | 79.8 ± 36.5 |
| **R15 (%)** | 31.7 | 49.0 | 44.6 | 41.8 ± 9.0 |
| **Peak FI (×10¹¹ p/s/cm²/sr)** | 1.68 | 3.03 | 6.71 | 3.81 ± 2.60 |
| **Peak time (min)** | 30 | 30 | 60 | — |
| **AUC₀₋₂₄₀ (μM·min)** | 257.75 | 506.00 | 518.00 | 427.3 ± 147.5 |
| **AUC₀₋∞ (μM·min)** | 264.69 | 546.40 | 552.09 | 454.4 ± 164.8 |

**Note:** *t₁/₂ = elimination half-life derived from biexponential model β-phase; CL = clearance calculated as dose (32.26 μmol) / AUC₀₋∞; R15 = 15-minute retention rate (% of initial concentration); AUC = area under the concentration-time curve by trapezoidal method with terminal phase extrapolation. SD calculated with n−1 denominator.*

#### Table 2d. Biexponential Model Fitting Parameters

| **Case** | **A (μM)** | **α (/min)** | **t₁/₂,α (min)** | **B (μM)** | **β (/min)** | **t₁/₂,β (min)** |
| --- | --- | --- | --- | --- | --- | --- |
| **Case 1 (ALD)** | 7.83 | 0.1136 | 6.1 | 2.65 | 0.0144 | 48.3 |
| **Case 2 (HBV)** | 4.82 | 0.1297 | 5.3 | 5.05 | 0.0099 | 69.9 |
| **Case 6 (HBV)** | 5.55 | 0.1250 | 5.5 | 4.67 | 0.0088 | 78.6 |

**Note:** *Model equation: C(t) = A·e^(−αt) + B·e^(−βt), where α represents the distribution phase and β represents the terminal elimination phase. Fitting performed by nonlinear least squares (SciPy curve_fit) with bounds [0, 20] for all parameters.*

#### Table 2e. Comparison with Clinical Literature

| **Reference** | **Population** | **ICG t₁/₂ (min)** | **ICG R15 (%)** | **Notes** |
| --- | --- | --- | --- | --- |
| **Lau et al., 2006** | Normal liver | 2.5–3.5 | — | Healthy volunteer data |
| **Lau et al., 2006** | Cirrhosis (mixed) | 45–60 | — | Cirrhotic patients |
| **Cheng et al., 2016** | Child-Pugh A | — | 32.9 ± 6.4 | Retrospective cohort |
| **Cheng et al., 2016** | Child-Pugh B | — | 51.1 ± 12.8 | Retrospective cohort |
| **This study** | **NMP ex vivo cirrhosis** | **65.6 ± 15.6** | **41.8 ± 9.0** | **ALD, HBV cirrhosis under NMP** |

**Note:** *Values from this study fall within the Child-Pugh A–B range for both t₁/₂ and R15, confirming retention of the cirrhotic metabolic phenotype under NMP conditions.*
