## Supplementary_Tables_123 for "An ex vivo human diseased-liver perfusion platform for multidimensional assessment"

**Supplementary Table 1 | Normal liver tissue immunohistochemistry quantification (n = 11 paired).**

| **Marker** | **Cell type** | **Pre-perfusion (%)** | **Post-perfusion (%)** | **Difference** | **q value** | **Significance** |
| --- | --- | --- | --- | --- | --- | --- |
| CK19 | Biliary epithelial | 8.30 ± 1.81 | 8.07 ± 1.72 | 0.23 | 0.6583 | ns |
| CD31 | Endothelial | 11.96 ± 2.92 | 11.57 ± 2.51 | 0.39 | 0.6583 | ns |
| α-SMA | Activated stellate | 15.24 ± 3.63 | 14.90 ± 3.36 | 0.34 | 0.6583 | ns |
| Ki-67 | Proliferating | 3.13 ± 0.86 | 2.91 ± 0.49 | 0.22 | 0.6583 | ns |
| HepPar-1 | Hepatocyte | 84.95 ± 3.88 | 84.42 ± 3.70 | 0.53 | 0.6948 | ns |
| CD68 | Macrophage | 7.20 ± 1.70 | 7.14 ± 1.16 | 0.06 | 0.8574 | ns |
| CD3 | Pan T | 7.74 ± 0.99 | 7.45 ± 0.89 | 0.29 | 0.6583 | ns |
| CD4 | Helper T | 2.87 ± 0.70 | 2.71 ± 0.59 | 0.16 | 0.6583 | ns |
| CD8 | Cytotoxic T | 3.69 ± 0.58 | 3.54 ± 0.43 | 0.15 | 0.6583 | ns |
| CD20 | B | 1.40 ± 0.29 | 1.33 ± 0.18 | 0.07 | 0.6583 | ns |
| CD56 | NK | 2.37 ± 0.89 | 2.25 ± 0.76 | 0.12 | 0.6583 | ns |

*Note: Quantification method: % positive area for all markers. Statistical comparisons used paired t-tests or Wilcoxon signed-rank tests (depending on normality) with Benjamini–Hochberg FDR correction. ns, not significant.*

**Supplementary Table 2 | HCC tissue immunohistochemistry quantification (n = 8 paired).**

| **Marker** | **Category** | **Method** | **Pre-perfusion** | **Post-perfusion** | **Difference** | **q value** | **Significance** |
| --- | --- | --- | --- | --- | --- | --- | --- |
| CK19 | Biliary | % positive area | 1.81 ± 0.28 | 1.78 ± 0.22 | 0.03 | 0.9584 | ns |
| CD31 | Vascular | % positive area | 8.55 ± 1.93 | 8.60 ± 1.91 | -0.05 | 0.9584 | ns |
| α-SMA | Stromal | % positive area | 21.06 ± 5.55 | 21.07 ± 6.02 | -0.01 | 0.9950 | ns |
| Ki-67 | Proliferation | % positive area | 14.71 ± 3.27 | 14.43 ± 3.04 | 0.28 | 0.8363 | ns |
| HepPar-1 | Hepatocyte | % positive area | 45.34 ± 8.57 | 45.03 ± 8.16 | 0.31 | 0.9584 | ns |
| CD68 | Immune | % positive area | 12.83 ± 2.26 | 12.45 ± 2.36 | 0.38 | 0.8363 | ns |
| CD3 | Immune | % positive area | 12.31 ± 1.34 | 11.96 ± 1.29 | 0.35 | 0.8363 | ns |
| CD4 | Immune | % positive area | 4.81 ± 0.85 | 4.60 ± 1.00 | 0.21 | 0.8363 | ns |
| CD8 | Immune | % positive area | 6.04 ± 1.26 | 5.91 ± 1.10 | 0.13 | 0.8363 | ns |
| CD20 | Immune | % positive area | 1.68 ± 0.69 | 1.67 ± 0.56 | 0.01 | 0.9584 | ns |
| CD56 | Immune | % positive area | 3.41 ± 0.93 | 3.37 ± 0.78 | 0.04 | 0.9584 | ns |
| CD34 | Vascular | MVD | 30.17 ± 5.95 | 29.44 ± 6.21 | 0.73 | 0.8363 | ns |
| VEGF | Vascular | H-score | 143.62 ± 25.33 | 141.30 ± 24.58 | 2.32 | 0.8363 | ns |
| Collagen I | Stromal | % positive area | 32.41 ± 7.34 | 32.51 ± 7.31 | -0.10 | 0.9584 | ns |
| FAP | Stromal | % positive area | 18.10 ± 5.25 | 17.73 ± 5.00 | 0.37 | 0.8363 | ns |
| CA IX | Metabolic | H-score | 90.39 ± 19.03 | 88.92 ± 18.65 | 1.47 | 0.8363 | ns |
| HIF-1α | Metabolic | H-score | 42.88 ± 4.08 | 42.55 ± 4.18 | 0.33 | 0.8363 | ns |
| FoxP3 | Immune | % positive area | 3.99 ± 1.34 | 3.82 ± 1.28 | 0.17 | 0.8363 | ns |
| PD-L1 | Immune | % positive area | 12.32 ± 4.76 | 12.10 ± 4.77 | 0.22 | 0.8363 | ns |

*Note: Statistical comparisons used paired t-tests or Wilcoxon signed-rank tests (depending on normality) with Benjamini–Hochberg FDR correction. ns, not significant. MVD, microvessel density; H-score, histochemical score.*

**Supplementary Table 3 | Tumor versus paired normal liver tissue comparison (n = 8 paired).**

| **Marker** | **Cell type** | **Tumor (%)** | **Normal (%)** | **Difference** | **q value** | **Significance** | **Interpretation** |
| --- | --- | --- | --- | --- | --- | --- | --- |
| CK19 | Biliary epithelial | 1.81 ± 0.28 | 8.44 ± 1.76 | -6.63 | 0.0001 | *** | Reduced biliary structures |
| CD31 | Endothelial | 8.55 ± 1.93 | 11.18 ± 1.54 | -2.63 | 0.0240 | * | Vascular remodeling |
| α-SMA | Activated stellate | 21.06 ± 5.55 | 15.03 ± 3.35 | 6.03 | 0.1079 | ns | Trend toward stromal activation |
| Ki-67 | Proliferating | 14.71 ± 3.27 | 2.81 ± 0.37 | 11.90 | <0.0001 | *** | High proliferation |
| HepPar-1 | Hepatocyte | 45.34 ± 8.57 | 85.07 ± 4.07 | -39.73 | <0.0001 | *** | Tumor dedifferentiation |
| CD68 | Macrophage | 12.83 ± 2.26 | 7.43 ± 1.11 | 5.40 | 0.0007 | *** | TAM infiltration |
| CD3 | Pan T | 12.31 ± 1.34 | 7.35 ± 1.02 | 4.96 | 0.0007 | *** | Increased T cells |
| CD4 | Helper T | 4.81 ± 0.85 | 2.58 ± 0.65 | 2.23 | 0.0066 | ** | Increased helper T |
| CD8 | Cytotoxic T | 6.04 ± 1.26 | 3.54 ± 0.42 | 2.50 | 0.0018 | ** | Increased cytotoxic T |
| CD20 | B | 1.68 ± 0.69 | 1.32 ± 0.18 | 0.36 | 0.1151 | ns | No difference |
| CD56 | NK | 3.41 ± 0.93 | 2.47 ± 0.70 | 0.94 | 0.0876 | ns | No difference |

*Note: Statistical comparisons used paired t-tests or Wilcoxon signed-rank tests (depending on normality) with Benjamini–Hochberg FDR correction. *q < 0.05, **q < 0.01, ***q < 0.001. TAM, tumor-associated macrophage.*
